# Predicting epilepsy surgery outcomes using dynamic tractography and intracortical propagation models

**DOI:** 10.64898/2026.12.25.26371481

**Authors:** Hiroshi Uda, Naoto Kuroda, Takumi Mitsuhashi, Masaki Sonoda, Ece Erder, Dominik Choromanski, Aimee F. Luat, Michael Cools, Eishi Asano

## Abstract

Interictal spikes recorded with intracranial EEG help identify resection targets in epilepsy surgery. Sparse electrode coverage makes it difficult to determine where spikes originate and how they propagate. We used dynamic tractography and intracortical propagation modeling to estimate spike sources and propagation routes. In temporal validation, we assessed whether adding a measure of spike source resection to a clinical model improved prediction of postoperative seizure freedom.

We studied 101 consecutive patients with drug-resistant focal epilepsy who had post-resection MRI and intracranial EEG recorded extraoperatively during slow-wave sleep and intraoperatively under isoflurane anesthesia. For each spike automatically detected in five-minute recordings, we fitted models of propagation through white matter, intracortical gray matter, or both to estimate its cortical source, onset time, and tissue-specific propagation velocities. We compared model fit and assessed within-patient differences in propagation velocity between recording states. We compared a clinical model that included complete resection of the seizure onset zone as a predictor with models that added a spike source resection index. We trained the outcome models on the first 81 patients and evaluated them in the subsequent 20. A sensitivity analysis assessed predictive performance with a larger training sample.

The combined model explained the most variance in spike peak latency (R² = 0.83 during sleep and 0.87 during anesthesia). Among the 57 patients who achieved seizure freedom, estimated spike sources were enriched in resected cortex across all models and in both recording states (Cohen’s *d* = 0.52–0.85, *P* < 0.001). In the temporally held-out cohort, adding each spike source resection index separately to the clinical model increased the area under the receiver operating characteristic curve from 0.72 to 0.83–0.90 for sleep and to 0.75–0.80 for anesthesia. The sensitivity analysis suggested better predictive performance with a larger training sample.

Accounting for both white matter and intracortical gray matter propagation best explained interictal spike timing. Adding a measure of spike source resection improved prediction of postoperative seizure freedom in temporal validation, suggesting that this approach may inform surgical planning.

## Introduction

Focal seizures involve networks of interconnected cortical regions.^1,2^ Identifying where interictal spikes originate and how they propagate may guide the selection of resection targets to achieve seizure freedom and neuromodulation targets to reduce seizure frequency.^3,4^ Intracranial EEG (iEEG) recordings have shown that spikes spread to other cortical regions.^5,6^ Because intracranial electrodes sample only a fraction of the brain, the earliest recorded spike may reflect propagation from an unsampled source.^7,8^

To address this sampling limitation, we previously developed dynamic tractography–based source localization, which estimates spike origins from differences in peak timing across intracranial electrodes and from white matter path lengths.^9,10^ Other studies have examined propagation along intracortical gray matter pathways.^11,12^ How well white matter, intracortical gray matter, and combined models explain spike timing across recording conditions, and how much their source estimates add to clinical outcome prediction, remain open questions.

Interictal spikes can be recorded during both extraoperative and intraoperative iEEG monitoring. Guidance on anesthetic selection for intraoperative iEEG remains limited, and understanding how spikes propagate under anesthesia may help clinicians interpret intraoperative recordings. In our previous study of 21 children with drug-resistant focal epilepsy who achieved post-resection seizure freedom, interictal spike rates were higher in the resected seizure onset zone (SOZ) than in unresected cortex during both slow-wave sleep and isoflurane anesthesia.^13^ Whether propagation velocities differ between these recording conditions along direct corticocortical white matter pathways or within intracortical gray matter remains unclear.

In the present study, we compared white matter, intracortical gray matter, and combined propagation models using extraoperative iEEG during slow-wave sleep and intraoperative iEEG under isoflurane anesthesia in the same patients. We evaluated how well each model explained spike peak latencies across electrodes and compared tissue-specific propagation velocities between recording conditions within patients. We then tested the hypothesis that adding a measure of spike source resection from each propagation model would improve prediction of postoperative seizure freedom beyond a clinical model that included complete resection of the SOZ as a predictor.

## Methods

### Patients

We conducted a retrospective, single-center observational cohort study. Patients were eligible if they (1) underwent an initial focal resection with curative intent for drug-resistant focal epilepsy at Children’s Hospital of Michigan between January 2007 and December 2025; (2) had 5-minute iEEG recordings sampled at 1,000 Hz in both states (slow-wave sleep and isoflurane anesthesia); (3) had at least 1 year of postoperative follow-up and an outcome classified according to the International League Against Epilepsy (ILAE) outcome scale^14^; and (4) underwent postoperative magnetic resonance imaging (MRI). **Supplementary Figure 1** shows the patient selection flowchart.

### iEEG recording

We recorded intraoperative iEEG immediately following electrode placement at a sampling frequency of 1,000 Hz with a hardware bandpass of 0.016–300 Hz (Neurofax; Nihon Kohden, Tokyo, Japan) (**Figure 1A**). General anesthesia was maintained with isoflurane at 1 vol%, and the end-tidal carbon dioxide partial pressure was maintained below 40 mm Hg.^13^ We used platinum subdural electrodes (10-mm center-to-center spacing) alone, a combination of subdural and depth electrodes (5-mm center-to-center spacing), or stereoelectroencephalography (sEEG) depth electrodes (3.5-mm center-to-center spacing).

**Figure 1.**
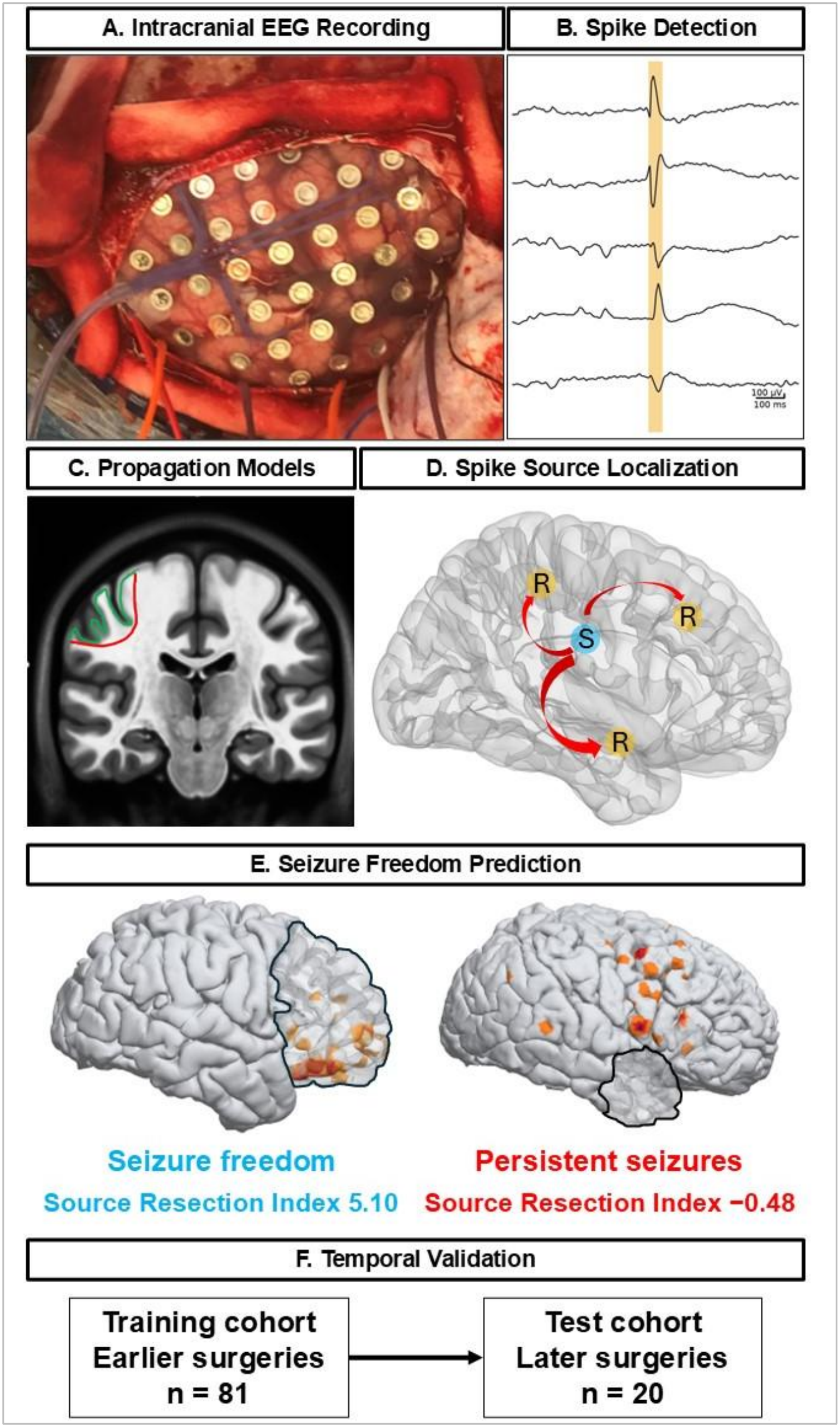
Study workflow for localizing interictal spike sources and predicting postoperative seizure freedom. **(A)** Intracranial EEG was recorded during slow-wave sleep and isoflurane anesthesia. **(B)** Spike peaks detected on at least three distinct bipolar channels within a 50-ms window defined an event. Peak latencies were measured relative to the earliest peak in that event. **(C)** The white matter model allows propagation along direct corticocortical white matter pathways (red), the gray matter model along intracortical gray matter pathways (green), and the combined model along either pathway. **(D)** For each event, we estimated the spike source (S) and its onset time by fitting predicted peak latencies to those observed at the receiving sites (R). For each event, we estimated one propagation velocity per tissue type represented in the fitted model. **(E)** The patient-level source–resection index compared spike source density (the number of estimated sources per candidate vertex) between resected and unresected cortex. Positive and negative values indicate, respectively, higher and lower source density in resected cortex relative to unresected cortex. **(F)** To assess whether the index improved prediction of seizure freedom (ILAE class 1), we fitted clinical models with and without the index in the earliest 81 surgical patients and evaluated them in the subsequent 20 patients.

After intraoperative iEEG recording, patients were transferred to the inpatient ward for continuous extraoperative video-iEEG, electrooculography, and electromyography. For each patient, we visually selected the earliest available artifact-free 5-minute epoch of slow-wave sleep at least 2 hours from any ictal event.^15,16^ We imported one 5-minute iEEG epoch from each recording condition into FieldTrip for analysis (https://www.fieldtriptoolbox.org).

### Electrode localization

We coregistered each patient’s post-implantation CT with the preoperative MRI to localize cortical electrode contacts on the reconstructed cortical surface. We visually verified contact locations against intraoperative photographs.^15,16^ Using FreeSurfer (https://surfer.nmr.mgh.harvard.edu),^17,18^ we mapped each contact from the patient’s cortical surface to the corresponding vertex on the fsaverage template (**Supplementary Figure 2A**).

### Spike detection

We visually reviewed the recordings and excluded electrodes with persistent artifacts. On bipolar channels, we detected interictal spikes as transient increases in the Hilbert envelope amplitude of 10–60 Hz activity above the detection threshold. We used the default threshold parameter (*k*_1_ = 3.65) of the open-source detector (https://github.com/EpiReC-ISARG/IED_detector).^19^ To obtain a polarity-independent timing marker, we defined spike peak time as the time at which the Hilbert envelope reached its maximum within each detected spike. For each patient and recording state, we grouped peaks into 50-ms windows, each starting at the earliest unassigned peak. Within each window, we retained the first peak from each bipolar channel and included only events with peaks on at least three distinct channels (**Figure 1B**).

### Cortical spike source and receiver regions of interest

We mapped all 327,684 vertices of the FreeSurfer fsaverage surface mesh (163,842 per hemisphere) to MNI152NLin2009aAsym space^20^ and treated each vertex as a candidate spike source. To assign white matter streamline endpoints, we defined a spherical source region of interest (ROI) with a 4-mm radius around each mapped vertex. For each bipolar recording site, we defined the receiver ROI as the union of two 4-mm-radius spheres centered on the mapped vertices corresponding to its two electrode contacts.

### Distances along white and gray matter pathways

We combined two tractography atlases in MNI152NLin2009aAsym space. The HCP-1065 atlas provided streamlines for long association tracts, such as the arcuate fasciculus, and commissural tracts, such as those traversing the corpus callosum.^21^ The superficial white matter atlas provided short association fibers, including U-fibers.^22^ **Supplementary Figure 3** shows the tract families included in these analyses.

We assigned an intra-cortical streamline endpoint to a source ROI only if the endpoint belonged to the same hemisphere as the source vertex. For each source–receiver pair, we defined the direct corticocortical white matter distance as the mean length of all streamlines with one endpoint in the source ROI and the other in the receiver ROI.

We constructed the cortical midthickness surface halfway between the white matter and pial surfaces of the MNI152NLin2009aAsym template. Within each hemisphere, we calculated the shortest path along the surface mesh from each source vertex to the vertex corresponding to each of the two contacts forming the bipolar recording site. We defined the intracortical gray matter distance as the mean of these two path lengths.

### Estimation of the spike source and propagation velocity

We fitted three propagation models to spike peak latencies during slow wave sleep and isoflurane anesthesia (**Figure 1C**). The direct corticocortical white matter model (white matter model) restricted propagation to white matter fibers connecting cortical regions. The intracortical gray matter model (gray matter model) restricted propagation through the cortical ribbon. The combined model incorporated both propagation routes. For each spike event, we used the earliest observed peak time as a fixed reference (*t*_ref_). The observed peak latency at receiver ROI *i* was 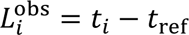, where *t_i_* is the peak time recorded at the corresponding bipolar site. For a candidate source ROI *s* and pathway *p*, the predicted peak latency was 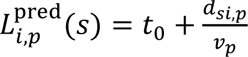, where *t*_0_ is the source onset time relative to the earliest observed peak, *d_si_*_,*p*_ is the pathway length from source ROI *s* to receiver ROI *i*, and *v_p_* is the corresponding propagation velocity. In the combined model, the predicted latency at each receiver ROI was the earliest arrival across the available pathways, 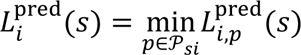, where 𝒫_*si*_ denotes the pathways available between source *s* and receiver ROI *i*. The combined model estimated separate white matter and gray matter velocities.

We adapted the interval-based approach of Withers *et al.*,^12^ who allowed propagation velocities of 1.70–5.30 m/s in white matter and 0.25–0.45 m/s in gray matter. Because we did not know how propagation velocities might differ between slow-wave sleep and isoflurane anesthesia, we used slightly wider ranges in both states (1.00–6.00 m/s for white matter and 0.20–0.50 m/s for gray matter). We limited travel time based on mean path length to 50 ms for white matter and 200 ms for gray matter. These limits applied from source onset and were independent of the 50-ms window used to group recorded peaks.

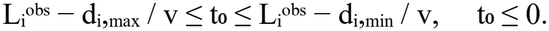

For each receiver i, the shortest and longest connecting streamlines defined the white matter distance bounds. The two contact-specific geodesic distances defined the intra-cortical gray matter bounds. In the inequality above, v denotes the velocity of the selected pathway and dᵢ,ₘᵢₙ and dᵢ,ₘₐₓ denote its distance bounds. A candidate source was feasible only if the onset intervals for all receivers overlapped at a common nonpositive time. The combined model used the earliest available arrival based on mean path lengths. An event was evaluable if at least one source and velocity solution satisfied all constraints.

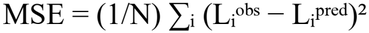

For each event independently, we selected the source vertex, onset time, and velocity or velocity pair that minimized the mean squared error (MSE) across the N receivers (**Figure 1D**). We optimized onset time and reciprocal velocities as continuous variables under the interval and travel-time constraints. Within an event, all receivers assigned to the same propagation tissue shared one velocity. We recorded no estimate for a tissue if no receiver used it.

### Model fit

We pooled receiver peaks across all events evaluable under each model and recording state. We calculated R² as one minus the residual sum of squares divided by the total sum of squares about the pooled observed mean. The root mean squared error (RMSE) was the square root of the mean squared residual across peaks.

### Propagation velocities and source-to-receiver distances

For each patient, model, tissue, and recording state, we took the median velocity across events that used that tissue for propagation. We used two-sided paired Wilcoxon signed-rank tests to compare these medians within patients with estimates in both states. We applied Bonferroni correction across four comparisons. For events in which the combined model selected both propagation tissues, we calculated the mean source-to-receiver Euclidean distance separately for receiver ROIs assigned to white matter and those assigned to gray matter. For each patient, we then calculated the median of these event-specific means for each group. We compared the patient-specific median Euclidean distances between the two groups using a two-sided paired Wilcoxon signed-rank test.

### Group visualization of modeled spike propagation

For each model, we grouped all evaluable events by the Desikan–Killiany region of each estimated source (**Supplementary Figure 2B**).^17^ We aligned trajectories to estimated source onset (0 ms) and advanced points in 1-ms steps to the predicted arrival time for each source–receiver pair.

### Resection mapping and postoperative seizure outcome

We generated resection masks on postoperative T1-weighted MRI using the MELD-PostOp scripts^23^ and mapped them to preoperative T1-weighted MRI using FreeSurfer EasyReg nonlinear registration. After manual review and correction in 3D Slicer (https://slicer.org/), we classified each candidate source ROI by its center vertex. We used the registration fusion approach implemented to obtain the MNI152 coordinates of each fsaverage vertex.^24^ We classified the ROI as resected if the nearest voxel in template space lay within the parenchymal resection mask and as unresected otherwise. We assessed seizure outcomes at least 1 year after surgery using the ILAE outcome scale. We defined seizure freedom as ILAE class 1 and seizure recurrence as all other classes. For localization analyses restricted to patients with an ILAE class 1 outcome, the resected region served as the operational reference for the epileptogenic zone.

For the resection analysis, we counted an event only if one candidate source vertex uniquely minimized the sum of squared errors. We optimized onset time and velocities separately for each candidate. If another vertex was within 10⁻⁶ ms² of the minimum, the event contributed to model fit but received no source count.

Let T denote the total number of eligible events before model-specific localization, N the number uniquely localized by the model, and C the number uniquely localized to resected tissue. Of the M = 327,684 candidate source vertices, K lay within the patient’s resection mask. To account for the proportion of candidate vertices within the mask, we calculated the patient-level source-resection index as follows.

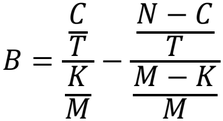

Positive values indicate that resected tissue accounted for a greater proportion of uniquely localized events than expected from its share of candidate vertices. Each event contributed at most one source location. When T > 0 and no event was uniquely localized, B = 0.

### Spike source overlap with resection and prediction of seizure freedom

Among patients with an ILAE class 1 outcome, we calculated one source-resection index per patient for each propagation model and recording state. We used a two-sided one-sample t-test to assess whether the mean index differed from zero. We report the mean index with its 95% confidence interval (CI), the two-sided P value, and Cohen’s d. After Bonferroni correction for six comparisons, we considered P < 0.0083 statistically significant.

We evaluated prediction of postoperative seizure freedom by temporal external validation at the same center (**Figures 1E–F**). We fitted logistic regression models in the earliest 81 surgical patients and evaluated them in the subsequent 20 for both recording states. We also repeated training and validation using chronological splits of 71/30 and 91/10 patients as a sensitivity analysis. Our baseline clinical model included two predictors—the number of antiseizure medications and whether resection of the clinically identified SOZ^25^ was incomplete. A higher medication count reflects greater epilepsy severity.^26^ Each extended model added one source-resection index for a given recording state and propagation model. We applied the fitted coefficients to the validation cohort and calculated the area under the receiver operating characteristic curve (AUROC) and the area under the precision–recall curve (AUPRC) with their 95% CIs. We calculated AUPRC as average precision, with seizure freedom as the positive outcome.

To explore the potential utility of our models in guiding surgical decision-making, we examined how observed seizure-freedom rates varied across ten 10-percentage-point intervals of predicted probability in the temporal validation cohort for the clinical model and its extensions incorporating source-resection indices derived from slow-wave sleep or isoflurane anesthesia. For each model, we selected the threshold that maximized the Youden index in the training cohort and predicted seizure freedom at or above that threshold.

### Statistical analyses

We performed all statistical analyses using Python (version 3.12.0), including one-sample t-tests, paired Wilcoxon signed-rank tests, logistic regression analyses, and ROC and PRC analyses. We report effect sizes, 95% CIs, and two-sided P values.

### Standard protocol approvals and patient consent

The study protocol was approved by the institutional review boards of Wayne State University (#048404MP2E). Written informed consent was obtained from all participants or from the legal guardians of pediatric patients; written assent from pediatric patients aged 13 years or older.

### Data availability

Upon acceptance of the manuscript, the iEEG data will be publicly available through OpenNeuro.

### Code availability

Upon acceptance of the manuscript, the analysis code will be publicly available on GitHub.

## Results

### Patients

We studied 101 consecutive patients who met the eligibility criteria (**Table 1; Supplementary Figure 1**). A median of 93 artifact-free electrode contacts per patient (IQR, 81–103) contributed to the bipolar channels used for analysis. Across the five-minute recordings, we identified 75,168 eligible spike propagation events, including 38,335 during slow-wave sleep and 36,833 during isoflurane anesthesia, with all 101 patients contributing events in both states. 57 had an ILAE class 1 outcome and 44 had an ILAE class 2 or higher outcome.

**Table 1.** Clinical Characteristics.

|  | **Overall cohort** | **Temporal external validation** |  |
|  |  | Training cohort | Test cohort |
|---|---|---|---|
| Patients, n | 101 | 81 | 20 |
| Median age at surgery, years [IQR] | 11.10 [5.90–14.50] | 11.20 [5.90–14.30] | 11.05 [5.90–15.23] |
| Sex, female, n (%) | 46 (45.54%) | 38 (46.91%) | 8 (40.00%) |
| Median antiseizure medications, n [IQR] | 2 [2–3] | 2 [2–3] | 2 [2–3] |
| Median artifact-free electrodes, n [IQR] | 93 [81–103] | 92 [81–101] | 100 [85.25–112] |
| Incomplete SOZ resection, n (%) | 24 (23.76%) | 20 (24.69%) | 4 (20.00%) |
| Postoperative seizure freedom, n (%) | 57 (56.44%) | 46 (56.79%) | 11 (55.00%) |

IQR = interquartile range. SOZ = seizure onset zone.

### Spike timing, propagation velocity, and distance

The combined model fitted 17,214 of 38,335 events during slow-wave sleep (44.90%) and 17,434 of 36,833 during isoflurane anesthesia (47.33%, **Supplementary Table 1**). It had the highest pooled R² in both states (0.83 and 0.87) (**Table 2**).

**Table 2.** Model Fit and Propagation Velocity During Slow-Wave Sleep and Isoflurane Anesthesia.

| **Recording state** | **Model** | **Patients with a velocity estimate, n** | **R<sup>2</sup>** | **RMSE, ms** | **Median white matter velocity, m/s [IQR]** | **Median gray matter velocity, m/s [IQR]** |
|---|---|---|---|---|---|---|
| **Slow-wave sleep** | White matter model | 101 | 0.80 | 4.48 | 1.28 [1.19–1.41] | NA |
|  | Gray matter model | 101 | 0.68 | 8.09 | NA | 0.48 [0.45–0.50] |
|  | Combined model | 101 | 0.83 | 5.80 | 1.20 [1.16–1.26] | 0.46 [0.44–0.48] |
| **Isoflurane anesthesia** | White matter model | 100 | 0.80 | 4.57 | 1.36 [1.20–1.55] | NA |
|  | Gray matter model | 101 | 0.79 | 6.81 | NA | 0.46 [0.44–0.48] |
|  | Combined model | 101 | 0.87 | 5.35 | 1.22 [1.17–1.29] | 0.46 [0.44–0.47] |

IQR = interquartile range. NA = not applicable. RMSE = root mean squared error.

Among patients with estimates in both states, the white matter model yielded higher median velocities under anesthesia than during sleep (1.36 vs 1.28 m/s, P = 0.004). The gray matter model yielded lower median velocities (0.46 vs 0.48 m/s, P = 0.011). In the combined model, neither difference remained significant after correction (white matter, 1.22 vs 1.20 m/s, P = 0.044, and gray matter, 0.46 vs 0.46 m/s, P = 0.263). **Supplementary Figure 4** shows the distributions of patient-specific median propagation velocities. In the combined model, the median source-to-receiver Euclidean distance was greater for white matter than for gray matter pathways during both slow-wave sleep (16.92 vs 10.31 mm) and isoflurane anesthesia (16.37 vs 10.19 mm, both P < 0.001). **Figure 2** and **Supplementary Videos 1–6** illustrate modeled spike propagation. **Supplementary Videos 7–10** show the white matter pathways along which spikes were estimated to propagate. **Supplementary Figure 5** shows the distributions of patient-specific median Euclidean source-to-receiver distances.

**Figure 2.**
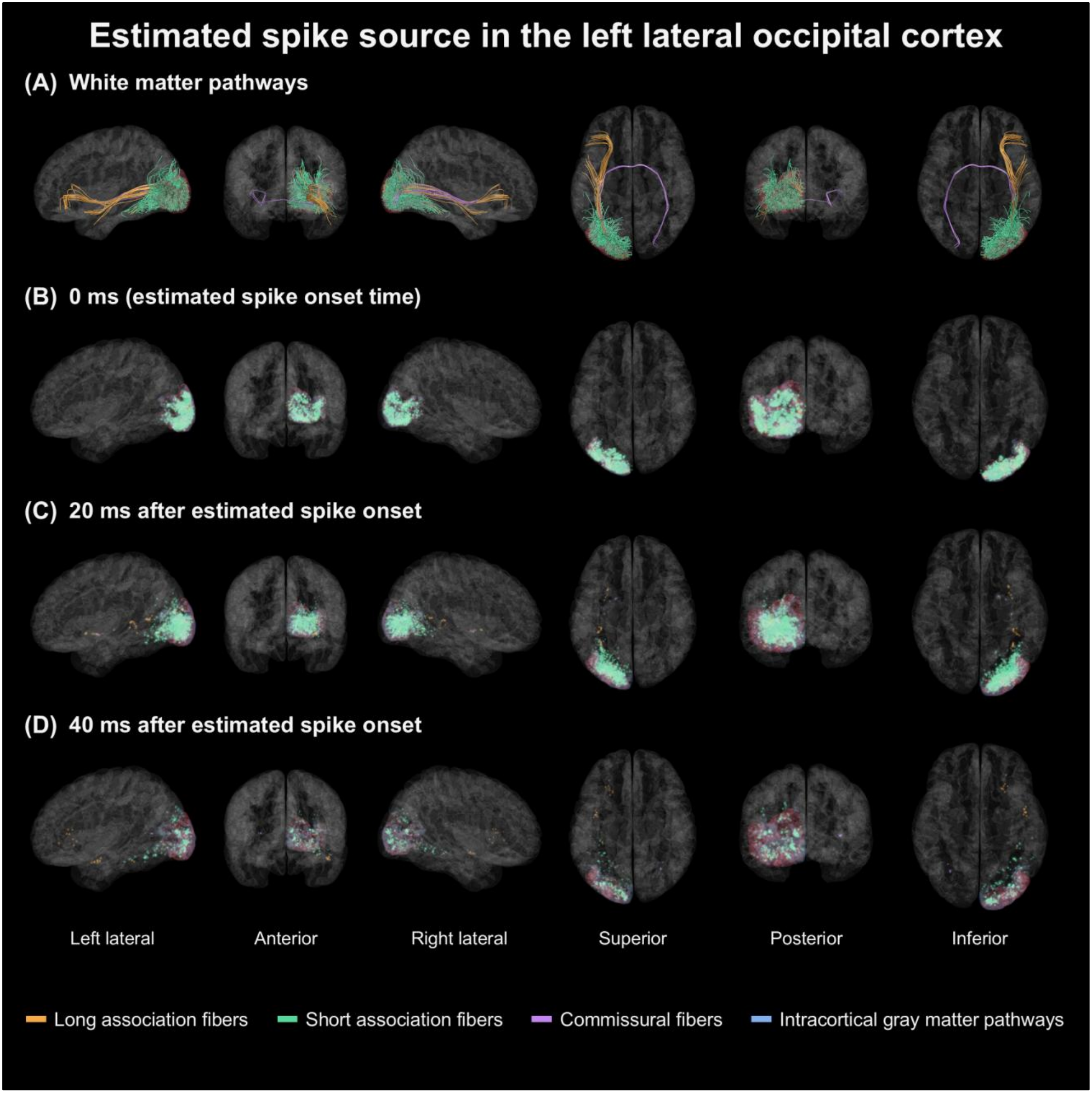
Modeled interictal spike propagation from the left lateral occipital cortex during slow-wave sleep. **(A)** The combined model identified the left lateral occipital cortex (pink) as a possible source in 388 events from 26 patients. Orange streamlines connect this region to left frontal cortex via the inferior fronto-occipital fasciculus (14 streamlines), left temporal cortex via the inferior longitudinal fasciculus (10), and the left superior parietal lobule via the vertical occipital fasciculus (2). Green streamlines show 777 short association fibers reaching nearby regions, including the left lingual and fusiform gyri. Four violet streamlines traverse the anterior commissure to the right lateral occipital cortex and lingual gyrus. **(B–D)** Points show modeled propagation at 0, 20, and 40 ms after estimated source onset, respectively. White matter pathways retain the colors in **(A)**. Pale blue points show intracortical gray matter propagation to left cortical regions including the cuneus, precuneus, and supramarginal gyrus. **Supplementary Videos 1-3** further illustrate the modeled spatiotemporal dynamics of interictal spike propagation through white matter, intracortical gray matter, or both.

### Enrichment of estimated spike sources in resected cortex among seizure-free patients

In the 57 seizure-free patients, mean source-resection indices exceeded zero for all three models in both states after Bonferroni correction (P < 0.001, **Figure 3**; **Supplementary Table 2**). The combined model had the largest standardized effect during sleep (Cohen’s d = 0.85) and anesthesia (d = 0.79).

**Figure 3.**
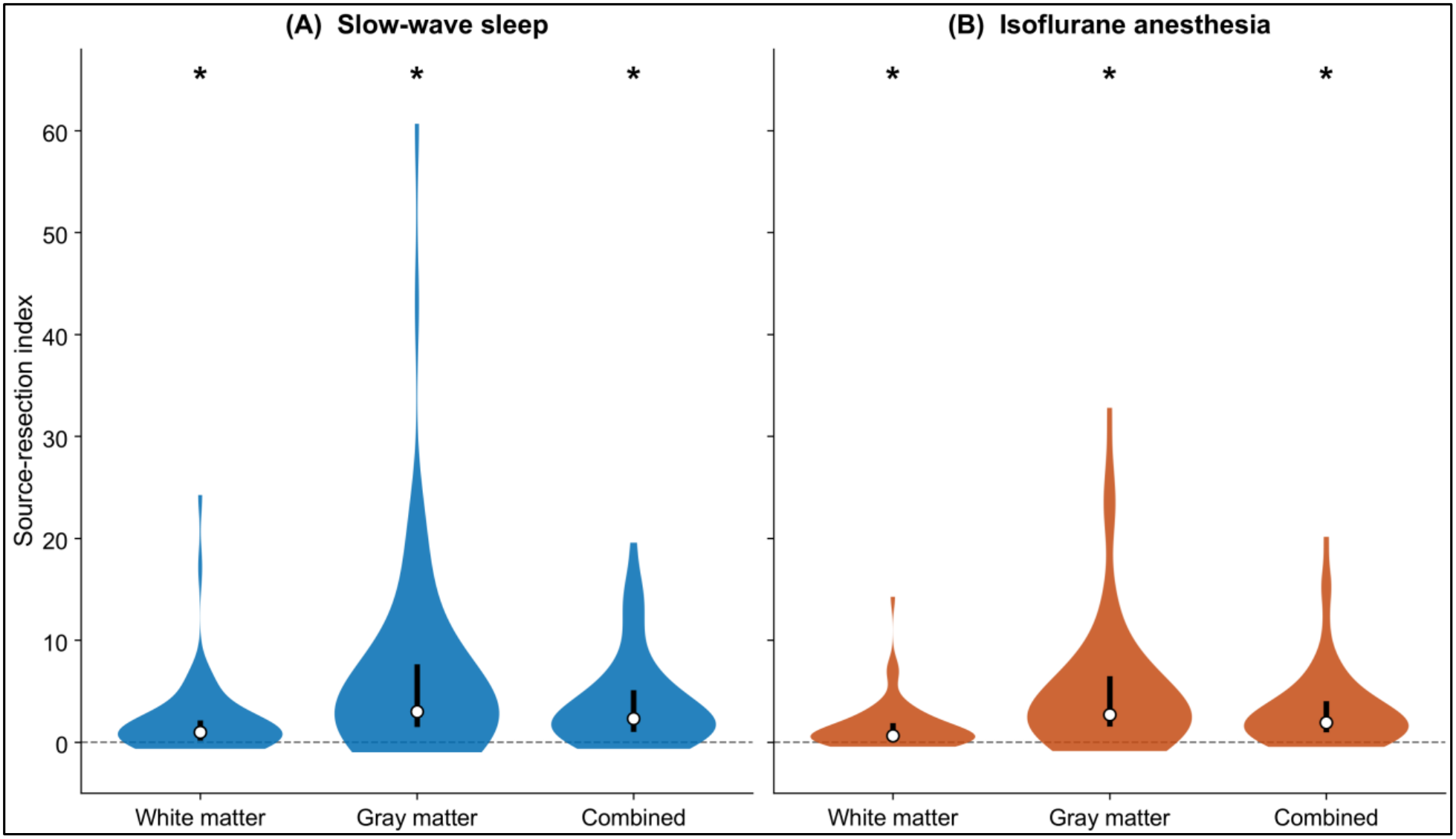
Source-resection indices in 57 seizure-free patients. Violin plots show the distribution of patient-specific indices for each model during **(A)** slow-wave sleep (blue) and **(B)** isoflurane anesthesia (orange). White dots indicate medians and black bars indicate interquartile ranges. The dashed line marks zero. Positive values indicate enrichment in resected cortex. Asterisks indicate that the mean index differed significantly from zero. \**P* < 0.0083 for a two-sided one-sample *t*-test against zero (Bonferroni correction for six comparisons).

### Temporal validation of seizure-freedom prediction

Eleven of the 20 validation patients achieved seizure freedom. The baseline clinical model yielded AUROC/AUPRC values of 0.72/0.73. Adding a patient-specific source–resection index improved both metrics, with numerically larger gains for indices derived from slow-wave sleep than for those derived from isoflurane anesthesia. Specifically, adding the sleep-derived index yielded AUROC/AUPRC values of 0.84/0.86 for white matter, 0.90/0.93 for gray matter, and 0.83/0.88 for the combined model (**Figure 4**). Adding the anesthesia-derived index yielded AUROC/AUPRC values of 0.75/0.80 for white matter, 0.77/0.81 for gray matter, and 0.80/0.82 for the combined model (**Supplementary Figure 6**).

**Figure 4.**
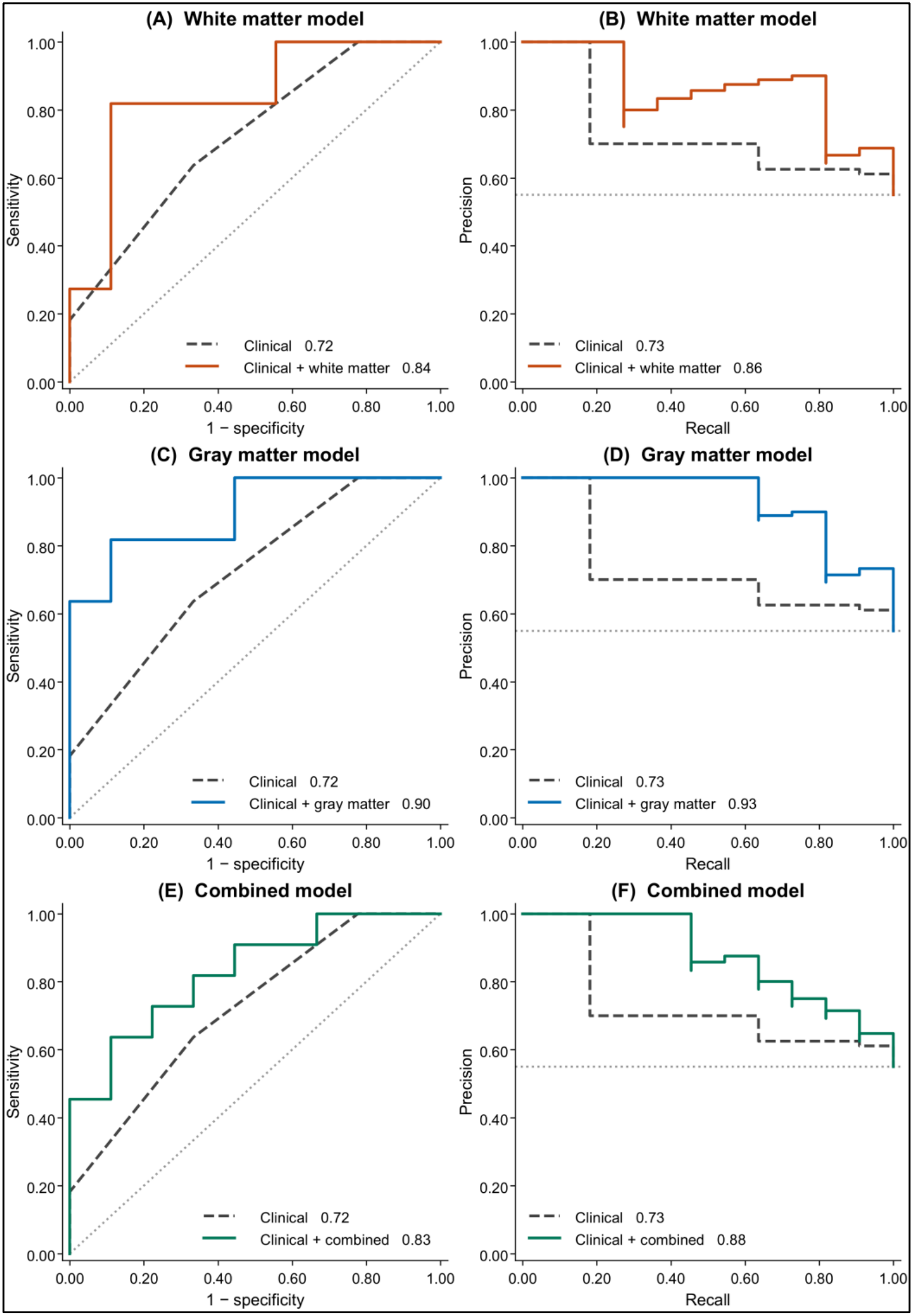
Prediction of postoperative seizure freedom in the temporal validation cohort. Receiver operating characteristic curves **(A, C, E)** and precision–recall curves **(B, D, F)** compare clinical predictors alone with the addition of the sleep-derived white matter, gray matter, or combined model index, respectively. Legend values indicate the area under each curve.

The sensitivity analysis suggested better predictive performance with a larger training sample. For the white matter model incorporating a patient-specific source–resection index derived from slow-wave sleep, AUROC increased from 0.79 to 0.84 to 0.92, and AUPRC increased from 0.84 to 0.86 to 0.96 across the 71/30, 81/20, and 91/10 training/test splits. Both metrics also increased across the training/test splits for all three propagation models, whether the source–resection index was derived from slow-wave sleep or isoflurane anesthesia (**Supplementary Table 3**).

**Figure 5A** shows observed seizure outcomes across predicted probability ranges for the baseline clinical model and for models that incorporated source–resection indices derived from slow-wave sleep iEEG. With the white matter model index added to the clinical model, 6 of 7 patients (85.71%) with a predicted probability of post-resection seizure freedom of ≥70% achieved seizure freedom. None of the four patients with a predicted probability <50% achieved seizure freedom. Across the three propagation models, adding a sleep iEEG-derived source–resection index increased positive predictive value from 70.00% to 75.00–87.50% and negative predictive value from 60.00% to 66.67–77.78% (**Figure 5B**).

**Figure 5.**
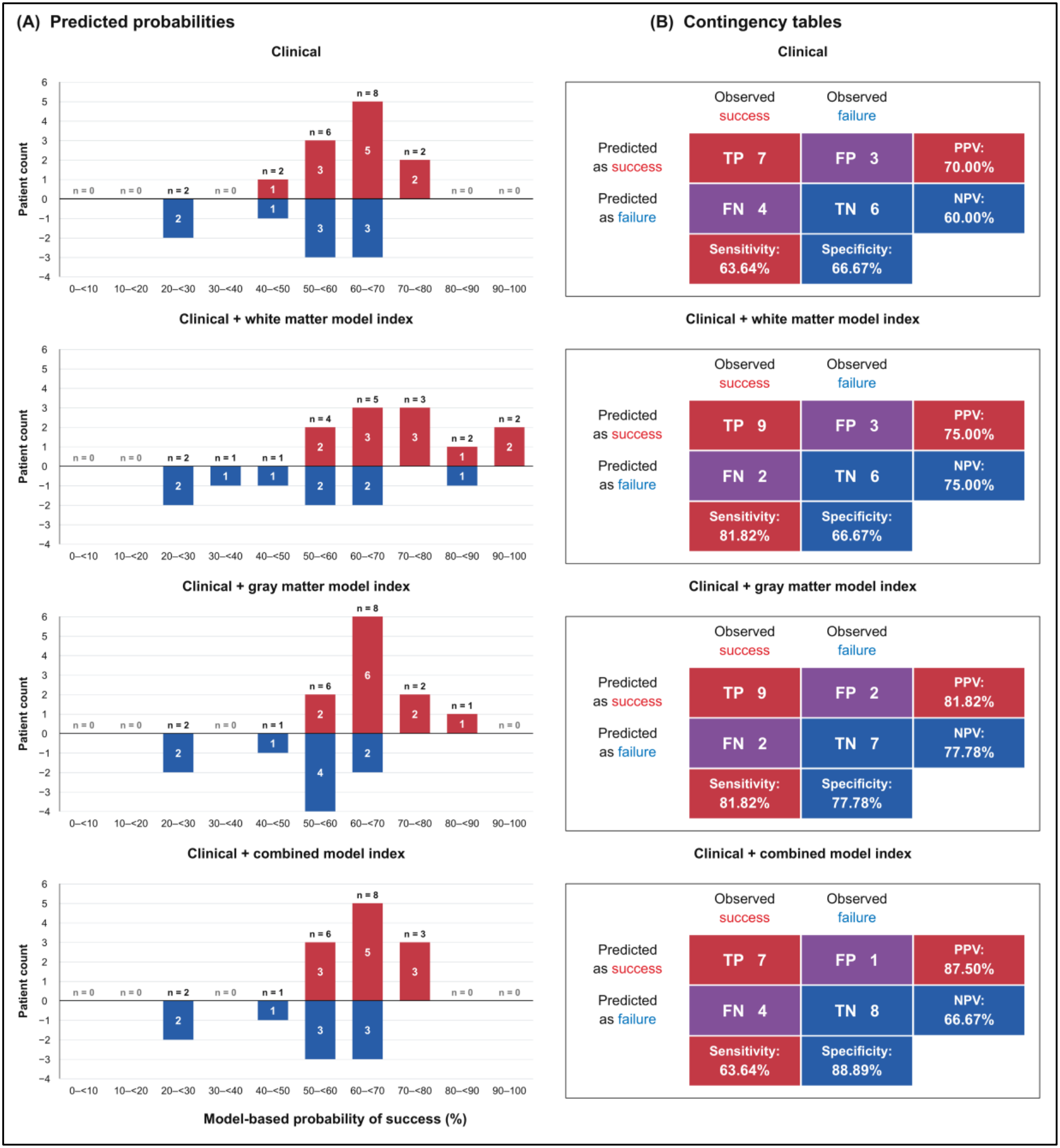
Predicted probabilities and observed seizure outcomes in the temporal validation cohort. Each row shows the clinical model alone or with one source-resection index derived from slow-wave sleep. **(A)** Bars show patients with seizure freedom (red, above zero) or persistent seizures (blue, below zero) by predicted probability of seizure freedom. Each n is the total per interval. **(B)** Classification of the 20 validation patients used model-specific thresholds selected in the 81 training patients. FN = false negative. FP = false positive. NPV = negative predictive values. PPV = positive predictive value. TN = true negative. TP = true positive.

With anesthesia iEEG-derived source–resection indices, positive predictive value ranged from 69.23% to 80.00%, and negative predictive value ranged from 53.33% to 71.43%. Both ranges spanned the corresponding values for the clinical model alone (**Supplementary Figure 7**).

## Discussion

### Principal novel findings

We developed three models that localized interictal spike sources and estimated propagation through white matter, intracortical gray matter, or both, using pathway lengths and differences in spike peak timing across intracranial electrodes. The combined model, allowing spikes from a single cortical source to reach different recording sites via either route, explained the most variance in spike timing, with pooled R² values of 0.83 during slow-wave sleep and 0.87 during isoflurane anesthesia (**Table 2**). In both recording states, Euclidean source-to-receiver distances were greater for propagation assigned to white matter than for propagation assigned to intracortical gray matter (**Supplementary Figure 5**). **Supplementary Videos 1–6** show group-level atlases of spike propagation from each of the 68 Desikan–Killiany cortical regions^17^ for each recording state and propagation model. These atlases may provide a reference for interpreting interictal spikes recorded with iEEG. The shared code enables researchers to visualize the estimated origins and propagation of selected discharges in three spatial dimensions over time.

Among the 57 patients who achieved post-resection seizure freedom, the source–resection index was positive at the group level across all three propagation models and both recording states, indicating enrichment of estimated spike sources in resected cortex (**Figure 3** and **Supplementary Table 2**). The combined model showed the largest standardized effects during slow-wave sleep (Cohen’s *d* = 0.85) and isoflurane anesthesia (*d* = 0.79). For temporal validation, we trained the outcome prediction models on the first 81 patients and tested them in the subsequent 20. Adding a sleep-derived source–resection index to the clinical model, which included completeness of seizure onset zone resection, increased AUROC from 0.72 to 0.83–0.90 and AUPRC from 0.73 to 0.86–0.93 across the three propagation models (**Figure 4**). The sensitivity analysis suggested better predictive performance with a larger training sample (**Supplementary Table 3**). These findings suggest that spike source localization may help localize the epileptogenic zone and improve prediction of post-resection seizure freedom.

### Mechanistic insights into spike propagation

The combined model, allowing spikes from a single cortical source to reach different recording sites via either white matter or intracortical gray matter, explained the greatest proportion of variance in spike peak latencies in both recording states (**Table 2**). Previous iEEG studies documented local intracortical traveling waves^27^ and modeled radial spread along the cortical surface.^11^ iEEG-tractography studies used white matter pathways to estimate spike sources^9^ and linked structural connectivity to interictal spike propagation.^6^ Building on the model that incorporated both propagation routes,^12^ we estimated route-specific velocities for individual spike events and compared pooled R² across the three models in paired recordings obtained during slow-wave sleep and isoflurane anesthesia. During slow-wave sleep, pooled R² values for the white matter, gray matter, and combined models were 0.80, 0.68, and 0.83, respectively (**Table 2**). Under isoflurane anesthesia, the corresponding values were 0.80, 0.79, and 0.87. This R² pattern is consistent with the hypothesis that a single spike event can reach some recording sites via white matter and others via intracortical gray matter.

White matter propagation was associated with approximately 60% greater Euclidean source-to-receiver distances than intracortical gray matter propagation, based on within-event comparisons during both slow-wave sleep and isoflurane anesthesia (**Supplementary Figure 5**). This finding is consistent with prior evidence that interictal discharge sequences requiring white matter propagation reached more distant recording sites.^12^ The two routes may play complementary roles; intracortical traveling waves can mediate local spread,^27^ and long-range white matter pathways may support rapid spread to distant regions.^28^ When both routes are involved, discharges may reach distant electrodes via white matter before slower intracortical waves reach nearby sites.^12^

The combined model assigned approximately 40% of source-to-receiver propagation paths to white matter and 60% to intracortical gray matter during both slow-wave sleep and isoflurane anesthesia. At the sequence level, a prior study found that 41% of interictal discharge sequences explained by its combined model required white matter propagation.^12^ In the present study, short association fibers accounted for most modeled white matter propagation paths. Long association fibers and interhemispheric commissural fibers accounted for <1% and <0.1% of these paths, respectively (**Supplementary Table 1**). These proportions should be interpreted in light of electrode coverage. Clinical electrode placement typically favors dense sampling near the suspected epileptogenic zone, with sparser coverage of distant regions, particularly in the contralateral hemisphere. In our cohort, electrode coverage was confined to the affected hemisphere in 91 of 101 patients (90.1%). This sampling pattern may have limited detection of long-range and interhemispheric spike propagation.

### Effects of isoflurane anesthesia on spike propagation speed

In the white matter–only model, the median estimated propagation velocity was higher under isoflurane anesthesia than during slow-wave sleep (1.36 vs 1.28 m/s). The corresponding estimates in the combined model were 1.22 and 1.20 m/s (**Supplementary Figure 4A and C**). In the intracortical gray matter–only model, the median estimated velocity was lower under anesthesia than during sleep (0.47 vs 0.48 m/s). The combined model yielded a median of 0.46 m/s in both states (**Supplementary Figure 4B and D**).

The combined model showed no detectable difference in estimated propagation velocity between recording states for either route. Allowing both routes may have yielded more biologically plausible assignments and attenuated the differences observed in the single-route models. These comparisons apply to source-to-receiver pairs for which propagation was inferred. Previous work found lower interictal spike rates during isoflurane anesthesia than during extraoperative recordings, with peak spike rates often recorded within the SOZ.^29^ Whether isoflurane limits how far individual spikes propagate remains unresolved.

### Clinical significance of spike source localization

Spike source localization using dynamic tractography and intracortical propagation modeling may help localize the epileptogenic zone and improve prediction of postoperative seizure freedom. The combined model, considering spike propagation via white and gray matter, explained the most variance in spike timing across electrodes. Among patients who achieved seizure freedom, estimated spike sources were enriched in resected cortex. The combined model showed the largest standardized effect during slow-wave sleep (Cohen’s d = 0.85, **Supplementary Table 2**). In temporal validation, adding a slow-wave sleep–derived source–resection index to the clinical model increased the AUROC from 0.72 to 0.83–0.90 and the AUPRC from 0.73 to 0.86–0.93 across the three propagation models (**Figure 4**). The index derived from the intracortical gray matter model yielded the highest AUROC (0.90) and AUPRC (0.93).

Ultimately, external validation across centers, iEEG recording methods, and epilepsy etiologies is needed to determine which source–resection index, if any, can best inform surgical planning. The sensitivity analyses suggested that predictive performance was higher with larger training samples. This pattern warrants testing whether adaptive modeling, in which models are updated as additional cases accrue, improves prediction of post-resection seizure freedom in subsequent patients.

Our findings are consistent with prior iEEG studies linking resection of estimated spike sources to postoperative seizure outcomes. Among 37 children with mapped spike propagation, overlap between the spike-onset zone and the resection yielded an AUROC of 0.79 for discriminating Engel class I from classes II–IV.^4^ In 32 adults, resection concordance with sources estimated using either the gray matter–only or the combined gray and white matter model classified outcomes with 72% accuracy, compared with 63% using the regions that most often contained the first-spiking electrodes.^12^ These findings support distinguishing spike sources from sites of spread when evaluating potential resection targets.

Adding a source–resection index derived from isoflurane anesthesia iEEG increased the AUROC from 0.72 to 0.75–0.80 and the AUPRC from 0.73 to 0.80–0.82 across the three propagation models (**Supplementary Figure 6**). These gains were numerically smaller than those obtained with the slow-wave sleep–derived indices. Isoflurane may have reduced the number of interictal spikes available for source localization or limited their propagation.^29^ Future studies should test whether source–resection indices derived from intraoperative iEEG under different anesthetic protocols improve prediction of postoperative seizure freedom. Previous work found that spike rates increased with sevoflurane concentration and were higher in the SOZ than at nonepileptic sites.^13^ Another approach is to record intraoperative iEEG during a brief interruption of propofol infusion.^30^

The source–resection index was calculated from the actual resection. Prospective studies should test whether an index calculated for a proposed resection after sEEG can inform counseling and treatment selection. In temporal validation, the clinical model augmented with the white matter source–resection index assigned a probability of postoperative seizure freedom ≥70% to seven patients, six of whom achieved seizure freedom (86%). None of the four patients with a predicted probability <50% achieved post-resection seizure freedom (**Figure 5A**). For patients with a low predicted likelihood of seizure freedom after resection, a question for prospective studies is whether neuromodulation can meaningfully reduce seizure frequency without resection. Long-term follow-up studies reported median seizure-frequency reductions of 69% at 5 years with anterior thalamic deep brain stimulation and 75% at 9 years with responsive neurostimulation. At least one seizure-free interval of ≥6 months occurred during follow-up in 16% of patients receiving deep brain stimulation^31^ and 28% of those receiving responsive neurostimulation.^32^

### Methodological considerations and limitations

We modeled each spike event as arising from a single cortical source, with one velocity shared by all paths assigned to each propagation route within that event. We allowed velocities to vary across events to accommodate potential differences in the pathways recruited. Distinct propagation patterns have been described in a study using magnetoencephalography.^33^ We used the earliest modeled arrival at each recording site to approximate the observed spike peak time.

We approximated intracortical path lengths using geodesic distances along the cortical midthickness surface because the recordings could not resolve the depth of propagation within the cortical ribbon. Human laminar recordings suggest that the layer of initial depolarization may differ between locally generated and propagated interictal spikes.^34^ Because we inferred propagation velocities from spike peak latencies, the estimates may reflect axonal conduction, synaptic transmission, and local neuronal recruitment.

We modeled white matter propagation using publicly available tractography atlases. In our prior analysis of 27 patients, stimulation-evoked propagation velocities estimated from patient-specific tractography correlated with those estimated from the HCP-1065 template for connections identified by both approaches (Pearson’s r = 0.80–0.81).^35^ Using atlas-derived pathways allows the toolbox to be applied to patients without individual diffusion tractography, facilitating its use across epilepsy centers. Patient-specific tractography could help assess how lesion-related changes in white matter anatomy affect estimates of spike propagation.

To accommodate possible differences between slow-wave sleep and isoflurane anesthesia, we used broader velocity ranges than those reported previously^12^ and applied the same bounds in both states. Route assignments, and therefore the observed distance differences, may depend on the velocity bounds, travel-time limits, and white matter connections represented in the tractography atlases.

The combined model yielded a source estimate and propagation route assignments for fewer than half of eligible spike events in each recording state (**Supplementary Table 1**). Events that could not be localized may have involved multiple sources, intermediate relays, or propagation velocities outside the specified ranges. Simultaneous cortical and thalamic sEEG during non-REM sleep has identified occasional spike sequences with timing consistent with propagation from the SOZ to the thalamus.^36^ Thalamic recordings were unavailable in our cohort, leaving potential cortico-thalamo-cortical relays untested. The 50-ms grouping window may also have combined unrelated spikes into a single event.

This retrospective study included predominantly children and adolescents who underwent focal resection at a single epilepsy center. Our findings may not generalize to adults, given age-related changes in conduction speed,^37^ or to patients considered unsuitable for resection. Because all patients underwent resective surgery, the generalizability of our group-level spike propagation atlases to patients who are not candidates for focal resection remains uncertain.

Five-minute samples may miss changes in spike distribution^38^ and propagation or longer cycles of interictal activity.^39^ Longer recordings could establish how reproducible source estimates are. Despite within-patient comparisons, medications, physiological conditions, and time since electrode implantation may have differed between recordings. We therefore cannot attribute state differences solely to isoflurane.

## Data Availability

Upon acceptance of the manuscript for publication in a peer-reviewed journal, the iEEG data will be made publicly available through OpenNeuro, and the analysis code will be made publicly available on GitHub.

## Acknowledgements

This work was supported by the National Institutes of Health (NS064033 to E.A.) and the Japan Society for the Promotion of Science (202560628 to H.U., and JP22J23281, JP22KJ0323, 202560576 to N.K.).

