## Supplemental document for "Predicting epilepsy surgery outcomes using dynamic tractography and intracortical propagation models"

This document includes three supplementary tables, seven supplementary figures, and legends for ten supplementary videos.


**Supplementary Table 1. Evaluable spike events and modeled propagation pathways.**

**Supplementary Table 2. Source-resection indices in 57 seizure-free patients.**

**Supplementary Table 3. Prediction of postoperative seizure freedom across three temporal validation splits.**

**Supplementary Figure 1. Patient selection flowchart.**

**Supplementary Figure 2. Electrode coverage and anatomical regions used in the propagation models.**

**Supplementary Figure 3. White matter pathways in the tractography atlases.**

**Supplementary Figure 4. Patient-specific propagation velocities by model and recording state.**

**Supplementary Figure 5. Patient-specific median Euclidean distances from source to receiver.**

**Supplementary Figure 6. ROC and precision–recall curves for isoflurane-derived indices.**

**Supplementary Figure 7. Prediction of seizure freedom using isoflurane-derived indices.**

**Supplementary Video Legends 1–3. Time course of modeled interictal spike propagation during slow-wave sleep (white matter, gray matter, and combined models).**

**Supplementary Video Legends 4–6. Time course of modeled interictal spike propagation during isoflurane anesthesia (white matter, gray matter, and combined models).**

**Supplementary Video Legends 7–8. White matter pathways used for spike propagations during slow-wave sleep (white matter and combined models).**

**Supplementary Video Legends 9–10. White matter pathways used for spike propagations during isoflurane anesthesia (white matter and combined models).**

### Supplementary Table 1. Evaluable spike events and modeled propagation pathways.

| Recording state | Model | Evaluable events, n (%) | Receiver ROIs, n | White matter pathways, n (%) | | | Intracortical gray matter pathway, n (%) |
|---|---|---|---|---|---|---|---|
| | | | | **Long association fibers** | **Short association fibers** | **Commissural fibers** | |
| Slow-wave sleep | White matter model | 9,143 (23.85%) | 35,898 | 236 (0.66%) | 35,620 (99.23%) | 42 (0.12%) | 0 (0.00%) |
| | Gray matter model | 15,966 (41.65%) | 60,869 | 0 (0.00%) | 0 (0.00%) | 0 (0.00%) | 60,869 (100.00%) |
| | Combined model | 17,214 (44.90%) | 68,241 | 218 (0.32%) | 29,861 (43.76%) | 42 (0.06%) | 38,120 (55.86%) |
| Isoflurane anesthesia | White matter model | 8,536 (23.17%) | 31,218 | 294 (0.94%) | 30,881 (98.92%) | 43 (0.14%) | 0 (0.00%) |
| | Gray matter model | 16,376 (44.46%) | 59,313 | 0 (0.00%) | 0 (0.00%) | 0 (0.00%) | 59,313 (100.00%) |
| | Combined model | 17,434 (47.33%) | 64,861 | 381 (0.59%) | 25,035 (38.60%) | 43 (0.07%) | 39,402 (60.75%) |

ROI = region of interest.

#### Supplementary Table 2. Source-resection indices in 57 seizure-free patients.

| | | Mean source-resection index [95% CI] | Two-sided P value | Cohen's d |
|---|---|---|---|---|
| **Slow-wave sleep** | White matter model | 2.11 [1.03–3.20] | $2.54 \times 10^{-4}$* | 0.52 |
| | Gray matter model | 6.69 [3.90–9.47] | $1.17 \times 10^{-5}$* | 0.64 |
| | Combined model | 3.93 [2.71–5.15] | $3.00 \times 10^{-8}$* | 0.85 |
| **Isoflurane anesthesia** | White matter model | 1.50 [0.85–2.15] | $2.40 \times 10^{-5}$* | 0.61 |
| | Gray matter model | 5.16 [3.35–6.96] | $4.33 \times 10^{-7}$* | 0.76 |
| | Combined model | 3.25 [2.15–4.35] | $1.96 \times 10^{-7}$* | 0.79 |

CI = confidence interval. ILAE = International League Against Epilepsy. * $P < 0.0083$ indicates significance after Bonferroni correction for three models in two recording states.

### Supplementary Table 3. Prediction of postoperative seizure freedom across three temporal validation splits

**(A) Slow-wave sleep**

| Prediction model | Sensitivity analysis<br>71 training / 30 validation<br>17/30 seizure-free | | Primary analysis<br>81 training / 20 validation<br>11/20 seizure-free | | Sensitivity analysis<br>91 training / 10 validation<br>6/10 seizure-free | |
|---|---|---|---|---|---|---|
| | **AUROC [95% CI]** | **AUPRC [95% CI]** | **AUROC [95% CI]** | **AUPRC [95% CI]** | **AUROC [95% CI]** | **AUPRC [95% CI]** |
| Clinical | 0.72 [0.54–0.90] | 0.71 [0.59–0.87] | 0.72 [0.51–0.94] | 0.73 [0.57–0.89] | 0.65 [0.28–1.00] | 0.69 [0.53–0.95] |
| Clinical + white matter model index | 0.79 [0.63–0.96] | 0.84 [0.71–0.96] | 0.84 [0.65–1.00] | 0.86 [0.70–1.00] | 0.92 [0.73–1.00] | 0.96 [0.87–1.00] |
| Clinical + gray matter model index | 0.86 [0.72–1.00] | 0.89 [0.77–0.98] | 0.90 [0.76–1.00] | 0.93 [0.83–1.00] | 0.96 [0.84–1.00] | 0.98 [0.89–1.00] |
| Clinical + combined model index | 0.63 [0.41–0.85] | 0.67 [0.53–0.86] | 0.83 [0.65–1.00] | 0.88 [0.74–0.98] | 0.83 [0.56–1.00] | 0.92 [0.78–1.00] |

AUPRC = area under the precision–recall curve. AUROC = area under the receiver operating characteristic curve. CI = confidence interval.

**(B) Isoflurane anesthesia**

| **Prediction model** | **Sensitivity analysis<br>71 training / 30 validation<br>17/30 seizure-free** | | **Primary analysis<br>81 training / 20 validation<br>11/20 seizure-free** | | **Sensitivity analysis<br>91 training / 10 validation<br>6/10 seizure-free** | |
| --- | --- | --- | --- | --- | --- | --- |
| | **AUROC [95% CI]** | **AUPRC [95% CI]** | **AUROC [95% CI]** | **AUPRC [95% CI]** | **AUROC [95% CI]** | **AUPRC [95% CI]** |
| Clinical | 0.72 [0.54–0.90] | 0.71 [0.59–0.87] | 0.72 [0.51–0.94] | 0.73 [0.57–0.89] | 0.65 [0.28–1.00] | 0.69 [0.53–0.95] |
| Clinical + white matter model index | 0.73 [0.54–0.92] | 0.78 [0.63–0.93] | 0.75 [0.52–0.97] | 0.80 [0.63–0.95] | 0.75 [0.39–1.00] | 0.84 [0.63–1.00] |
| Clinical + gray matter model index | 0.78 [0.61–0.95] | 0.83 [0.70–0.94] | 0.77 [0.55–0.99] | 0.81 [0.64–0.96] | 0.88 [0.61–1.00] | 0.92 [0.74–1.00] |
| Clinical + combined model index | 0.79 [0.62–0.96] | 0.82 [0.68–0.95] | 0.80 [0.58–1.00] | 0.82 [0.65–0.98] | 0.83 [0.49–1.00] | 0.87 [0.65–1.00] |

AUPRC = area under the precision–recall curve. AUROC = area under the receiver operating characteristic curve. CI = confidence interval.

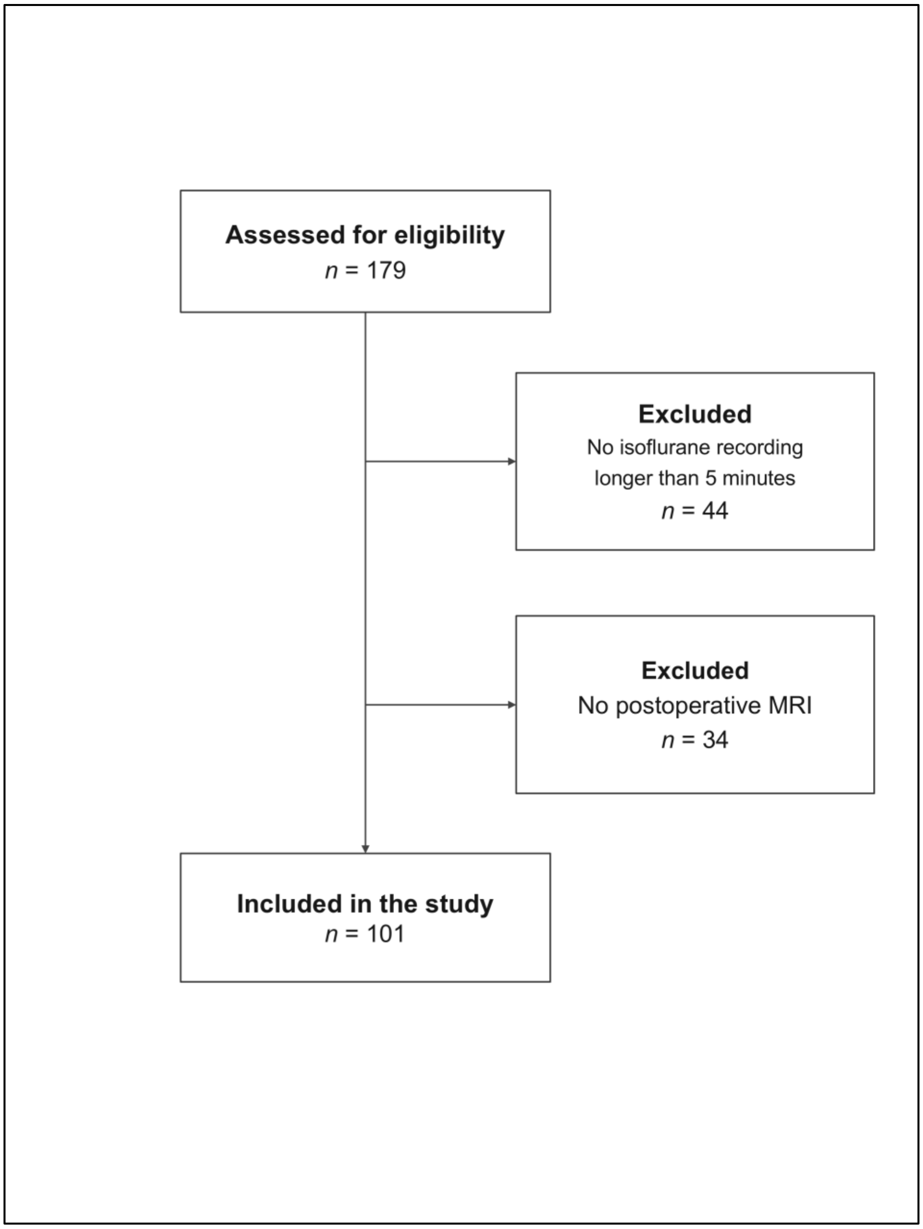


**Supplementary Figure 1. Patient selection flowchart.** We screened 179 patients who underwent intracranial EEG (iEEG). We excluded 44 patients without an intraoperative iEEG recording lasting more than 5 minutes under isoflurane anesthesia and 34 without postoperative MRI. The final cohort comprised 101 consecutive patients who met the eligibility criteria.

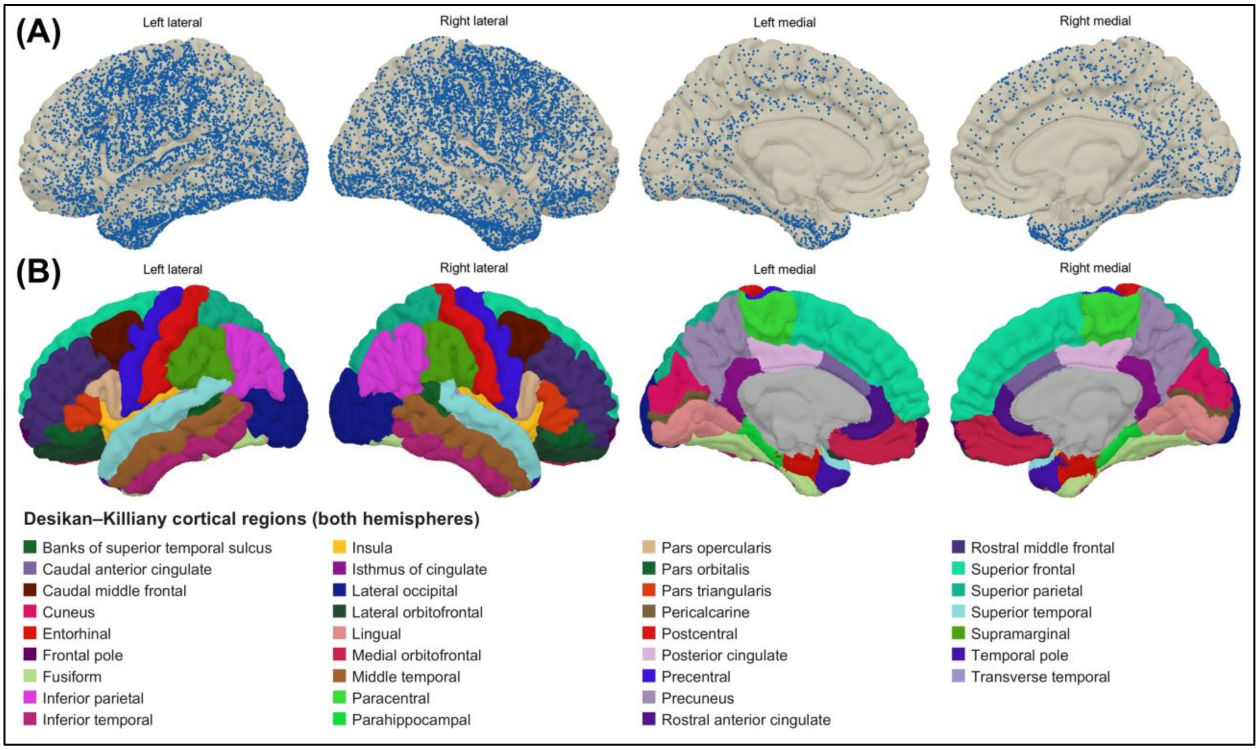


**Supplementary Figure 2. Electrode coverage and anatomical regions used in the propagation models. (A)** Blue dots mark the electrode contacts used in the analysis. From left to right, the cortical surfaces show the left lateral, right lateral, left medial, and right medial views. **(B)** The same views show the 34 Desikan–Killiany cortical regions in each hemisphere. Corresponding regions have the same color on both sides.

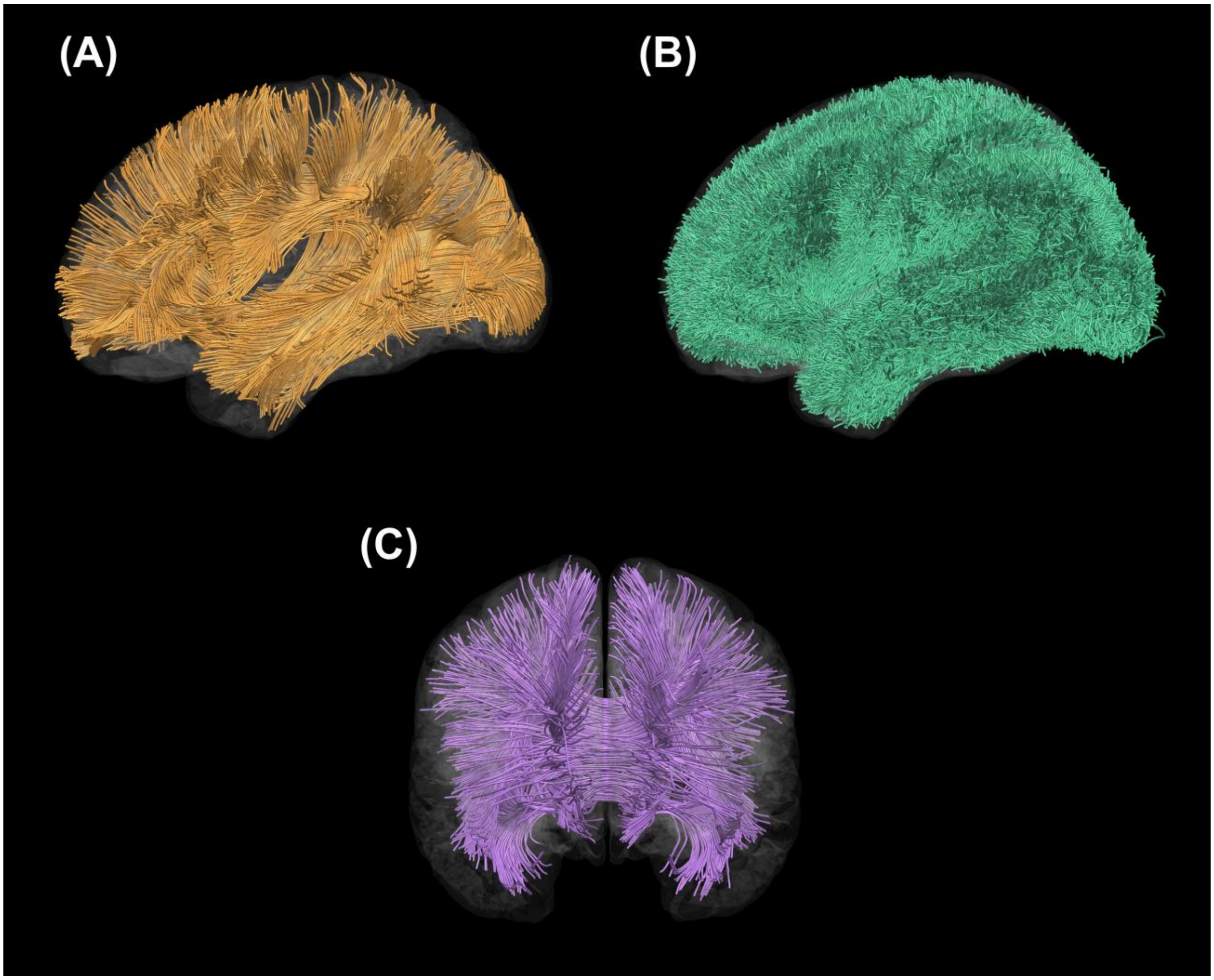


**Supplementary Figure 3. White matter pathways in the tractography atlases.** **(A)** Long association fibers from the Yeh atlas (4,289 streamlines) (Yeh, 2022). **(B)** Short association fibers from the Román superficial white matter atlas (196,091 streamlines) (Román *et al.*, 2022). **(C)** Commissural fibers from the Yeh atlas (1,241 streamlines) (Yeh, 2022).

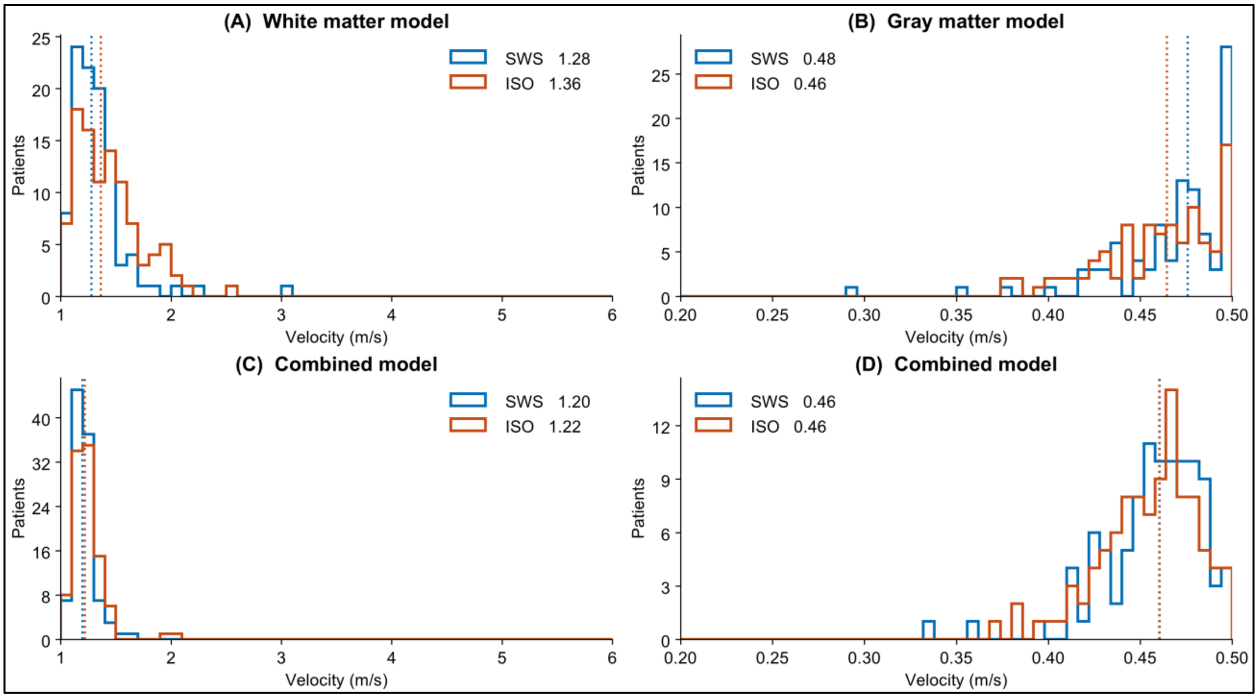


**Supplementary Figure 4. Patient-specific propagation velocities. (A, B)** White matter and gray matter models. **(C, D)** White matter and gray matter velocities in the combined model. Each patient contributed one median per tissue and state when estimable. Blue represents slow-wave sleep (SWS) and orange isoflurane anesthesia (ISO). Dotted lines and legend values indicate cohort medians in m/s.

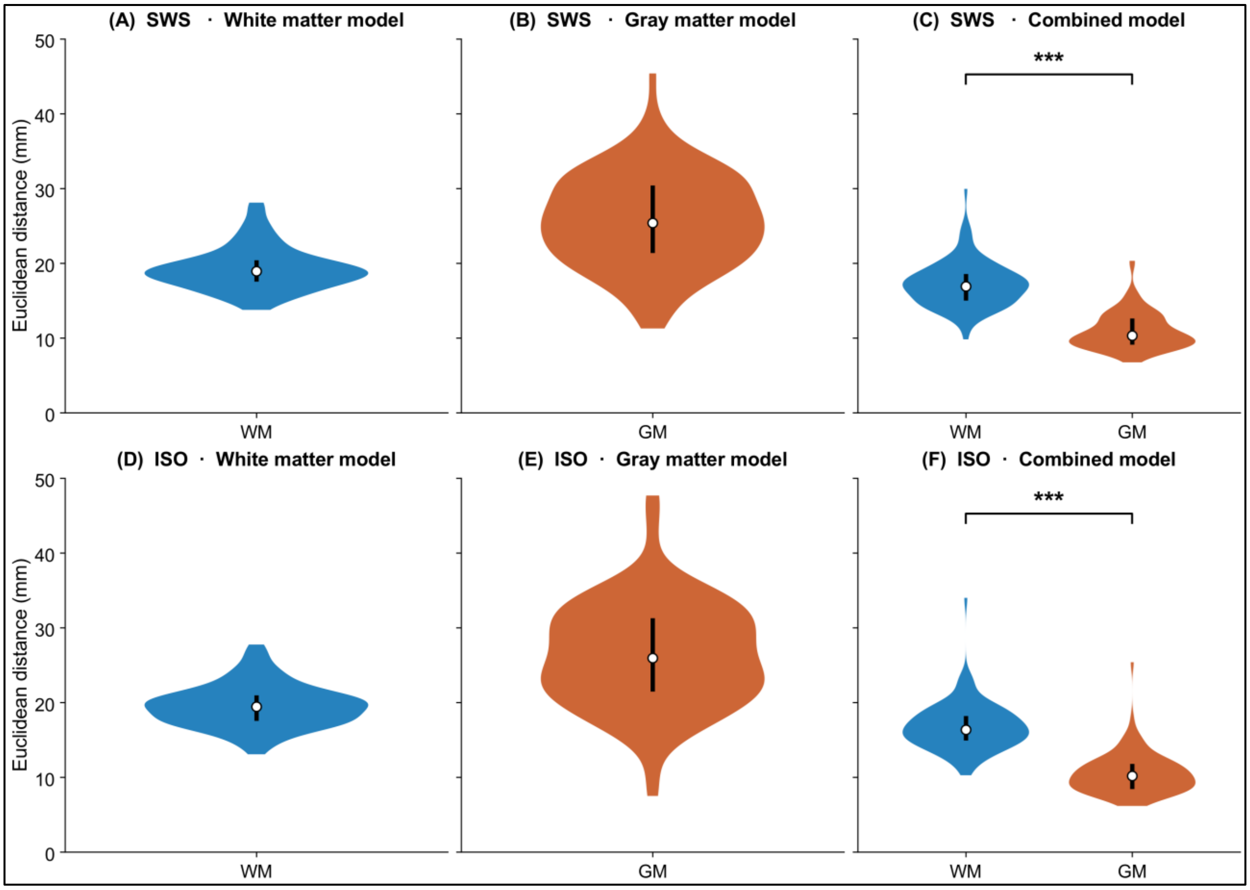


**Supplementary Figure 5. Patient-specific median Euclidean distances from source to receiver.** Violin plots show the distribution of patient medians during slow-wave sleep (SWS, A–C) and isoflurane anesthesia (ISO, D‑F). For each patient, we averaged distances across receivers within each event and pathway, then took the median across events. Single-pathway models included all evaluable events. The combined model included only events with both white matter (WM, blue) and gray matter (GM, orange) propagation **(C, F).** White dots indicate cohort medians and black bars indicate interquartile ranges. ***$P < 0.001$ by two-sided paired Wilcoxon signed-rank tests (101 patients during sleep and 100 during anesthesia). In one patient, the combined model accounted for the timing of all spikes recorded under isoflurane anesthesia using intracortical gray matter propagation alone.

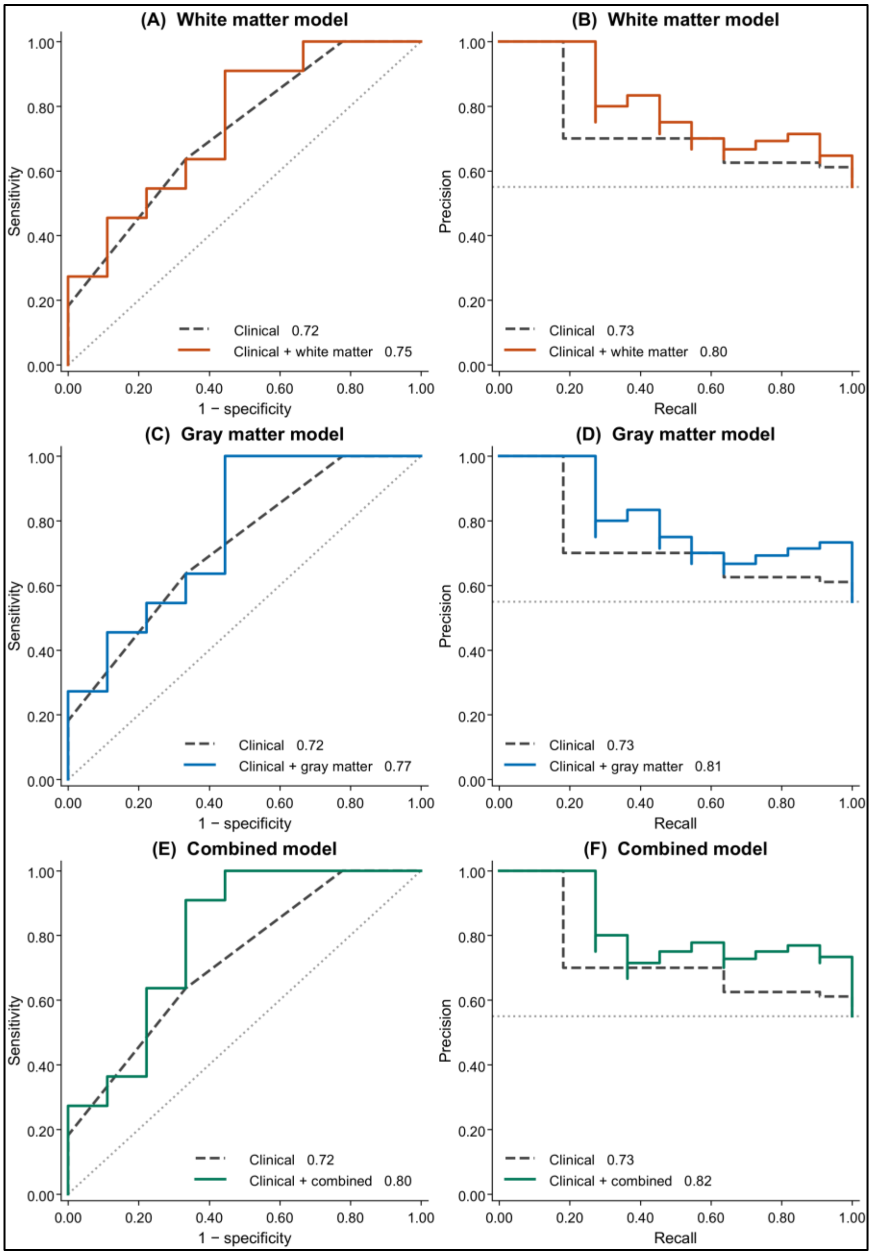



**Supplementary Figure 6. Prediction of postoperative seizure freedom in the temporal validation cohort.** Receiver operating characteristic curves **(A, C, E)** and precision–recall curves **(B, D, F)** compare clinical predictors alone with the addition of the anesthesia-derived white matter, gray matter, or combined model index, respectively. Legend values indicate the area under each curve.

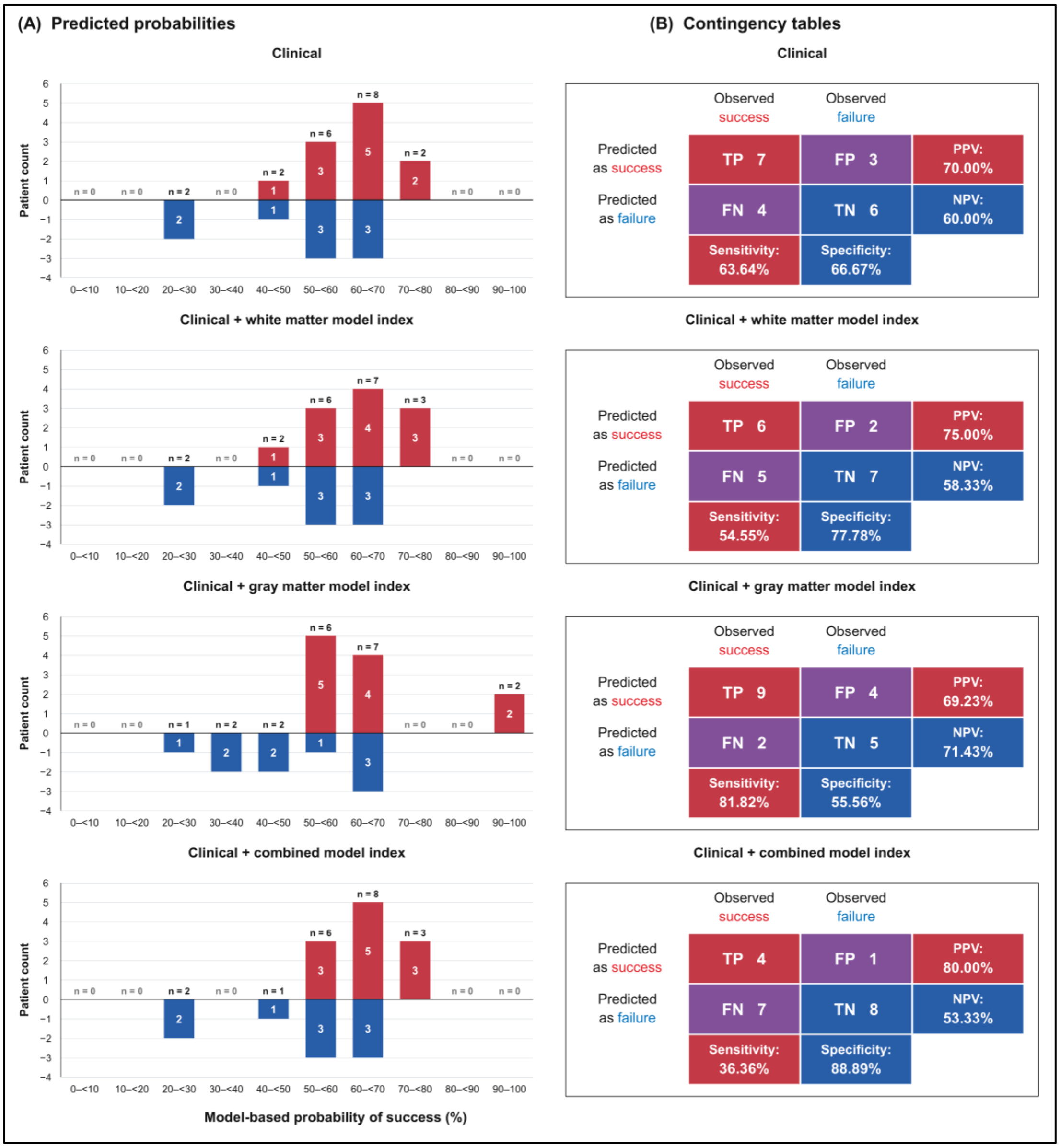



Clinical

| | Observed success | Observed failure | |
|---|---|---|---|
| Predicted as success | TP 7 | FP 3 | PPV: 70.00% |
| Predicted as failure | FN 4 | TN 6 | NPV: 60.00% |
| | Sensitivity: 63.64% | Specificity: 66.67% | |

Clinical + white matter model index

| | Observed success | Observed failure | |
|---|---|---|---|
| Predicted as success | TP 6 | FP 2 | PPV: 75.00% |
| Predicted as failure | FN 5 | TN 7 | NPV: 58.33% |
| | Sensitivity: 54.55% | Specificity: 77.78% | |

Clinical + gray matter model index

| | Observed success | Observed failure | |
|---|---|---|---|
| Predicted as success | TP 9 | FP 4 | PPV: 69.23% |
| Predicted as failure | FN 2 | TN 5 | NPV: 71.43% |
| | Sensitivity: 81.82% | Specificity: 55.56% | |

Clinical + combined model index

| | Observed success | Observed failure | |
|---|---|---|---|
| Predicted as success | TP 4 | FP 1 | PPV: 80.00% |
| Predicted as failure | FN 7 | TN 8 | NPV: 53.33% |
| | Sensitivity: 36.36% | Specificity: 88.89% | |

**Supplementary Figure 7. Predicted probabilities and observed seizure outcomes in the temporal validation cohort.** Each row shows the clinical model alone or with one source-resection index derived from isoflurane anesthesia. **(A)** Bars show patients with seizure freedom (red, above zero) or persistent seizures (blue, below zero) by predicted probability of seizure freedom. Each n is the total per interval. **(B)** Classification of the 20 validation patients used model-specific thresholds selected in the 81 training patients. FN = false negative. FP = false positive. NPV = negative predictive values. PPV = positive predictive value. TN = true negative. TP = true positive.

### Supplementary video legends

**Supplementary Video 1. Time course of modeled interictal spike propagation during slow-wave sleep (white matter model).** Six views show modeled propagation from each region (pink) in 1-ms steps from estimated onset. Points follow all equally optimal source solutions at their estimated velocities. Orange, green, and violet indicate long association, short association, and commissural fibers, respectively. bankssts: banks of the superior temporal sulcus. The source regions of interest (ROIs) will be presented in alphabetical order by ROI name (see **Supplementary Figure 2**).

**Supplementary Video 2. Time course of modeled interictal spike propagation during slow-wave sleep (gray matter model).** Six views show modeled propagation from each region (pink) in 1-ms steps from estimated onset. Points follow all equally optimal source solutions at their estimated velocities. Pale blue indicates intracortical gray matter propagation. bankssts: banks of the superior temporal sulcus. The source regions of interest (ROIs) will be presented in alphabetical order by ROI name (see **Supplementary Figure 2**).

**Supplementary Video 3. Time course of modeled interictal spike propagation during slow-wave sleep (combined model).** Six views show modeled propagation from each region (pink) in 1-ms steps from estimated onset. Points follow all equally optimal source solutions at their estimated velocities. Orange, green, and violet indicate long association, short association, and commissural fibers, respectively. Pale blue indicates intracortical gray matter propagation. bankssts: banks of the superior temporal sulcus. The source regions of interest (ROIs) will be presented in alphabetical order by ROI name (see **Supplementary Figure 2**).

**Supplementary Video 4. Time course of modeled interictal spike propagation during isoflurane anesthesia (white matter model).** Six views show modeled propagation from each region (pink) in 1-ms steps from estimated onset. Points follow all equally optimal source solutions at their estimated velocities. Orange, green, and violet indicate long association, short association, and commissural fibers, respectively. bankssts: banks of the superior temporal sulcus. The source regions of interest (ROIs) will be presented in alphabetical order by ROI name (see **Supplementary Figure 2**).

**Supplementary Video 5. Time course of modeled interictal spike propagation during isoflurane anesthesia (gray matter model).** Six views show modeled propagation from each region (pink) in 1-ms steps from estimated onset. Points follow all equally optimal source solutions at their estimated velocities. Pale blue indicates intracortical gray matter propagation. bankssts: banks of the superior temporal sulcus. The source regions of interest (ROIs) will be presented in alphabetical order by ROI name (see **Supplementary Figure 2**).

**Supplementary Video 6. Time course of modeled interictal spike propagation during isoflurane anesthesia (combined model).** Six views show modeled propagation from each region (pink) in 1-ms steps from estimated onset. Points follow all equally optimal source solutions at their estimated velocities. Orange, green, and violet indicate long association, short association, and commissural fibers, respectively. Pale blue indicates intracortical gray matter propagation. bankssts: banks of the superior temporal sulcus. The source regions of interest (ROIs) will be presented in alphabetical order by ROI name (see **Supplementary Figure 2**).

**Supplementary Video 7. Direct corticocortical white matter pathways used for spike propagations during slow-wave sleep (white matter model).** Six views show distinct streamlines for each source region (pink), including all tied source estimates. Orange, green, and violet indicate long association, short association, and commissural fibers, respectively. bankssts: banks of the superior temporal sulcus. White matter pathways from the regions of interest (ROIs) will be presented in alphabetical order by ROI name (see **Supplementary Figure 2**).

**Supplementary Video 8. Direct corticocortical white matter pathways used for spike propagations during slow-wave sleep (combined model).** Six views show distinct streamlines for each source region (pink), including all tied source estimates. Orange, green, and violet indicate long association, short association, and commissural fibers, respectively. bankssts: banks of the superior temporal sulcus. White matter pathways from the regions of interest (ROIs) will be presented in alphabetical order by ROI name (see **Supplementary Figure 2**).

**Supplementary Video 9. Direct corticocortical white matter pathways used for spike propagations during isoflurane anesthesia (white matter model).** Six views show distinct streamlines for each source region (pink), including all tied source estimates. Orange, green, and violet indicate long association, short association, and commissural fibers, respectively. bankssts: banks of the superior temporal sulcus. White matter pathways from the regions of interest (ROIs) will be presented in alphabetical order by ROI name (see **Supplementary Figure 2**).

**Supplementary Video 10. Direct corticocortical white matter pathways used for spike propagations during isoflurane anesthesia (combined model).** Six views show distinct streamlines for each source region (pink), including all tied source estimates. Orange, green, and violet indicate long association, short association, and commissural fibers, respectively. bankssts: banks of the superior temporal sulcus. White matter pathways from the regions of interest (ROIs) will be presented in alphabetical order by ROI name (see **Supplementary Figure 2**).
